# Disentangling associations between socioeconomic deprivation and genetic diagnosis in rare developmental conditions in the 100,000 Genomes Project

**DOI:** 10.64898/2026.12.16.26370528

**Authors:** Sana Amanat, Joanna Kaplanis, Tom Marchant, Hilary C Martin, Matthew E Hurles, Sarah Lindsay

## Abstract

**Background:** Equitable access to genomic diagnosis requires understanding how recruitment and genetic factors influence diagnostic outcomes; however, the association between socioeconomic deprivation and diagnostic yield in rare developmental disorders (DD) is not well characterised.

**Methods:** Using genetic, clinical and socioeconomic deprivation data from the 100,000 Genomes Project (100kGP), we examined diagnostic yield and inheritance patterns of diagnostic variants across deprivation deciles in 16,025 participants with DD (8,823 trios and 7,202 non-trios).

**Results:** Participants from the most deprived areas were overrepresented and less likely to be recruited as trios. Although overall diagnostic yield was similar across deciles, de novo diagnoses were more common in less deprived trios; this persisted after adjusting for mutation burden, autozygosity and ancestry. Conversely, higher homozygous recessive rates in more deprived areas were fully explained by autozygosity and ancestry. Notably, participants with South Asian ancestry had higher odds of receiving a homozygous recessive diagnosis compared to European ancestry participants, even after accounting for autozygosity.

**Conclusions:** These findings show that genetic and non-genetic factors, including ancestry, consanguinity, *de novo* mutation burden and socioeconomic deprivation, jointly shape diagnostic outcomes in 100kGP.

## BACKGROUND

Rare conditions are estimated to affect 3.5% to 5.9% of the global population[1]. Among those affected, patients with rare developmental disorders often face additional challenges, including poorer physical health and long, complex diagnostic journeys[2]. These difficulties can be compounded for individuals from socioeconomically disadvantaged backgrounds, who may experience greater emotional strain and more barriers to accessing healthcare[3,4].

The 100,000 Genomes Project (100kGP)[5] sequenced 34,075 participants in England with rare conditions, along with their family members where available. Although genome sequencing is increasingly used as a primary diagnostic tool, overall diagnostic rates remain relatively low, with only 20–40% of patients receiving a genetic diagnosis [6].

Previous research has explored both genetic and non-genetic factors that may influence the likelihood of receiving a diagnosis. For example, the Deciphering Developmental Disorders (DDD) study, which included more than 13,500 families, found that recruitment as a parent-offspring trio (child, mother, and father) increases the odds of diagnosis[6]. In contrast, factors such as premature birth, increased homozygosity, and African ancestry were associated with lower diagnostic rates. However, this study did not assess the role of socioeconomic deprivation.

Recruitment as a trio is particularly valuable for identifying *de novo* genetic variants, but provides less additional benefit for detecting recessive homozygous diagnoses. Relatedly, findings from the IMAGINE study indicated that individuals with diagnostic inherited copy number variants (CNVs) were over-represented in more socioeconomically deprived areas compared with those with diagnostic de novo CNVs [2].

More broadly, socioeconomic deprivation is associated with substantial inequalities in health and disability, as well as inequities in referral to and attendance at specialist genetic services. Evidence from a US paediatric genetics centre suggests that the primary barrier lies upstream of referral to specialist genetic services, with lower neighbourhood resources linked to incomplete referrals rather than differences in diagnostic yield once specialist care is accessed[7]. In addition, recent evidence indicates that socioeconomic deprivation in the UK is associated with inequities in access to diagnosis and care within the rare condition community[3]. The mode of inheritance may itself carry socioeconomic consequences, with children with inherited variants waiting longer for educational support and more likely to live in deprived areas than those with *de novo* variants[8]. Despite this, the relationship between socioeconomic deprivation and diagnostic yield in rare genetic conditions remains poorly characterised. We sought to explore the relationship between socioeconomic deprivation and diagnostic yield in families by identifying comparable participant groups and integrating information on socioeconomic deprivation, clinical and genomic data from 16,025 participants with rare developmental disorders in the 100kGP.

## METHODS

### Defining families with rare developmental disorders in 100kGP

We restricted our analysis to 100kGP (data release V18) participants with rare developmental disorders (DD participants). These were defined as participants exhibiting one of the five most frequent Human Phenotype Ontology (HPO) terms seen in participants in the DDD study; HP:0001263 Global developmental delay, HP:0000750 Delayed speech and language development, HP:0000252 Microcephaly, HP:0001250 Seizures and HP:0000729 Autistic behaviour, or any descendant terms of the above HPO terms. Participants were removed from this cohort if the age of onset or average age of onset was above 16 years for the disease category under which they were recruited, or they had been recruited for neurodegenerative disease in the 100kGP [9,10]. Participants were also included if they were recruited in the ‘Neurodevelopmental disorders’ disease sub-group in the 100kGP. The total number of DD participants identified were 19,438 accounting for ∼57% of the total rare disease (34,075) participants recruited in the 100kGP. These participants are further categorised into trios (child, father and mother) and non-trios (child with either parent as duos or only a child as singleton). Restricting to all participants (proband and parents) to have genomic sequencing data in the AggV2 multi-sample dataset [11] (which is aligned to GRCh38), resulted in 9,698 DD trios and 7,698 DD non-trios (Supplementary Figure 1).

### Extracting socioeconomic deprivation information from routine health data

Socioeconomic deprivation was assessed using the Index of Multiple Deprivation (IMD) deciles, a composite measure of relative deprivation for small geographic areas in the United Kingdom. IMD is calculated at the level of Lower Layer Super Output Areas (LSOAs), each comprising approximately 400-1,200 households. Decile 1 represents the most deprived 10% of areas, while decile 10 represents the least deprived 10% (Supplementary Table 1) [12,13]. The IMD score is derived from seven domains including income, employment, health deprivation and disability, education, skills, and training barriers to housing and services, living environment and crime. We restricted our analyses to IMD scores aggregated into deciles, as participants were recruited across the time of several IMD data releases and IMD deciles are comparable between releases.[14,15]

There are multiple IMD deciles per participant within Hospital Episode Statistics (HES) and to select the IMD decile closest to the registration date in 100kGP, we extracted ‘imd04_decile’ from HES apc/op/ae, ‘admidate’ from hes-apc; and ‘registration_date’ from the participant information. In case of a missing record in hes-apc, we extracted ‘apptdate’ from hes-op or ‘arrivaldate’ from hes-ae, where available. We selected the IMD decile from hes-apc closest to the registration date. We repeated the same process for hes-op and hes-ae to fill in the missing values where records were available. We note that deprivation deciles are assigned based on participants’ residential locations and therefore reflect area-level, rather than individual-level, deprivation. We were able to extract an IMD decile for 8,838 trios (91%) and 7,321 non-trios (95%) (Supplementary Figure 1).

### Extracting diagnostic variants in DD trios and non-trios stratified by socioeconomic deprivation decile

We extracted diagnostic variants for DD participants from the clinically interpreted dataset available for the 100kGP. Diagnostic variants are defined as those classified by NHS clinical scientists using the American College of Medical Genetics and Genomics (ACMG) variant classification guidelines [16] and the Association for Clinical Genomic Science (ACGS) [17] as pathogenic or likely pathogenic and associated with families whose case has been fully or partially solved (reported as case solved family ‘yes’ or ‘partially’ in Genomic Medicine Services exit questionnaire) in the 100kGP, which describes if the variant sufficiently explains the genetic basis of the phenotype of the participant. These variants include single nucleotide variants (SNV) and small insertion/deletion (INDELs), but not Copy Number Variants (CNVs), as they are not readily accessible within the clinically interpreted dataset. We extracted 3,717 diagnostic variants mapped to the GRCh38 reference genome for DD participants stratified by socioeconomic deprivation status. The genotypes were extracted from AggV2 multi-sample VCFs and 55 variants were removed due to missing genotypes in probands. The remaining 3,662 variants were subdivided into those in trios and non-trios; 2,166 diagnostic variants were carried by trios and 1,496 diagnostic variants by non-trios. For trios and non-trios, additional information on the segregation pattern of the diagnostic variants was extracted from the clinically interpreted dataset where available and in case of missing or conflicting information it was manually assessed based on genotype of proband and parents where available, genes, proband sex, and the number of diagnostic variants per gene.

In trios, manual assessment was performed on 302 variants and thirty two diagnostic variants were removed due to a participant having more than one diagnosis (e.g. both *de novo* and inherited or multiple inherited segregation categories). The final number of diagnostic variants for trios included in this analysis are 1,158 *de novo* in 1,147 participants and 976 inherited in 763 participants (Supplementary Figure 1, Supplementary Table 2). In non-trios, manual assessment was performed on 368 variants and sixteen variants were removed due to participants being assigned to multiple diagnostic categories (e.g. compound heterozygous or homozygous and ‘other’ category). The final number of diagnostic variants for non-trios included in this analysis are 1,453 in 1,253 non-trios (Supplementary Figure 1, Supplementary Table 2).

After removing dual diagnosed participants, the final number of DD participants with socioeconomic deprivation status included in this analysis are 16,025 split into 8,823 trios and 7,202 non-trios. Diagnostic yield was assessed as the number of DD participants with diagnostic variants in each socioeconomic deprivation decile normalised by the total relevant numbers of DD participants recruited in each decile.

### Genetic ancestry

Genomics England provides estimated probabilities of genetic ancestry for each participant calculated using Principal Component Analysis (PCA) and pairwise analysis across a set of 195,829 high confidence biallelic SNPs. We used a threshold of probability >0.8 to assign a super-population ancestry across aggV2: European (EUR) 79.7%, South Asian (SAS) 9.2%,African (AFR), 2.56%, East Asian (EAS) 0.66%, Admixed American (AMR) 0.3% and 7.54% of participants were unassigned [18]. DD participants were then classified into EUR, SAS and ’other’, which included AFR, AMR, EAS and those with unassigned ancestry. In the final DD cohort (N=16,025), 75.5% were EUR (N=12,093), 10.9% SAS (N=1,752) and 13.6% other (N=2,180).

### *De novo* diagnosis analysis

We restricted the de novo analyses to trios with genome-wide de novo mutation (DNM) calls (SNVs and INDELs), generated as previously described[19]. Participants with ≥200 de novo SNVs were excluded from analyses involving DNM count. We first regressed the DNM count in the 7,554 trios with DNM calls with parental age at childbirth, IMD decile as well as ancestry (coded as a categorical variable EUR, SAS or other) in the following negative binomial generalised linear model (GLM) using an identity link (for interpretability). The dispersion parameter was first estimated from a standard log-link negative binomial fit and fixed at that value for the identity link model. The model specification was as follows:

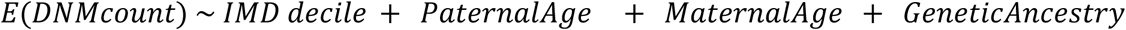

We subsequently fit the following logistic regression in the 7,420 trios that also had F_ROH_ available, on a binary variable (*DeNovoDiagnosis*) where 1 encoded whether the participant had a *de novo* diagnosis and 0 if not. The model accounts for the number of DNMs directly as well as ancestry, GMC trust, number of recorded HPO terms, IMD decile and F_ROH_, scaled by 100 for interpretability. The genomic medicine centre (GMC) trust is the recruiting NHS Trust within the 100kGP (i.e. the regional clinical centre through which participants were enrolled and phenotyped). The HPO terms were extracted from the participant phenotype table available in the Genomics England Research Environment. The number of HPO terms per person were scaled to mean 0, SD 1 prior to fitting. The model is as follows:

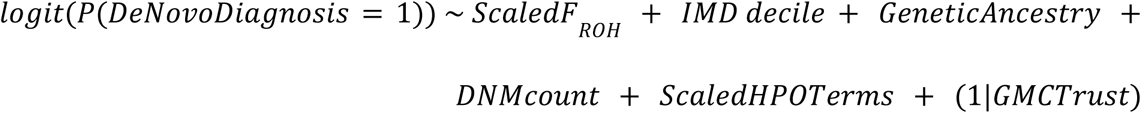

Collinearity was assessed in both models by examining the variance inflation factor of the variables. In sensitivity analyses, the model was rerun in a subset restricted to individuals of EUR ancestry, excluding those with recessive diagnoses, and including age at study registration as an additional covariate.

To assess whether the observed association between socioeconomic deprivation and de novo diagnostic yield could be attributable to differential trio recruitment across deprivation strata, we performed an inverse probability weighting (IPW) sensitivity analysis. Since de novo diagnoses can only be ascertained in trios, the de novo analysis is necessarily restricted to trio participants, who are not a random sample of all DD participants. To account for this, we modelled the probability of trio recruitment as a function of IMD decile, genetic ancestry, FROH and GMC trust using logistic regression (denominator model). Stabilised weights were constructed as the ratio of a marginal model, predicting trio recruitment from IMD decile alone (numerator model) , to the denominator model probability. These stabilised inverse probability weights were trimmed at the 99th percentile to reduce the influence of extreme weights. The de novo diagnosis model was then refitted using these weights via a weighted logistic regression with a quasibinomial family to account for the non-integer weights.

### Recessive diagnosis analysis

We investigated the extent of autozygosity among DD participants with recessive diagnoses caused by diagnostic homozygous variants. To assess this, we used runs of homozygosity (ROH) scores generated by Genomics England using Illumina’s ROH Caller [20]. We then divided the cumulative ROH >1MB by the total length of the human genome to derive the fraction of runs of homozygosity (F_ROH_).

To explore the factors influencing homozygous diagnoses, we fitted a binomial generalised additive model (GAM) with a logit link, using a single penalised smooth for F_ROH_ (k=5), with Restricted Maximum Likelihood (REML) smoothing on 15,750 participants (with non-missing genetic ancestry and F_ROH_) accounting for genetic ancestry, family type (trio/non-trio), IMD decile, number of HPO terms (scaled to mean 0, SD 1) and F_ROH_, scaled by 100 for interpretability.

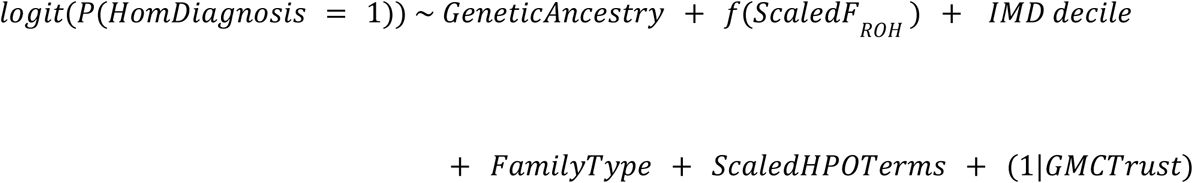

The above non-linear specification of FROH provided a better fit than a linear specification however for interpretability, we additionally report effect size estimates from the linear model:

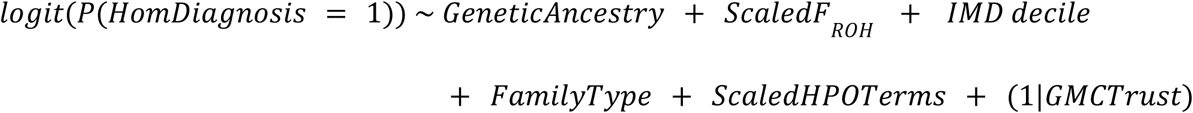

We calculated the Pearson correlation coefficients for all continuous variables. Multicollinearity was evaluated by calculating the variance inflation factor for all predictors. We also refit the above models after restricting the analysis to the F_ROH_ range observed in EUR ancestry (F_ROH_: 0-0.18). We also ran the above model on a subset of 7,420 trios with DNM count and included this as a covariate in the model.

To explore the factors influencing compound heterozygous diagnoses, we fitted the following binomial GAM with a logit link and REML estimation on 15,750 participants, with FROH as a linear term and recruiting centre (GMC trust) as a random effect, accounting for genetic ancestry, family type (trio/non-trio), IMD decile, number of HPO terms (scaled to mean 0, SD 1) and F_ROH_, scaled by 100 for interpretability.

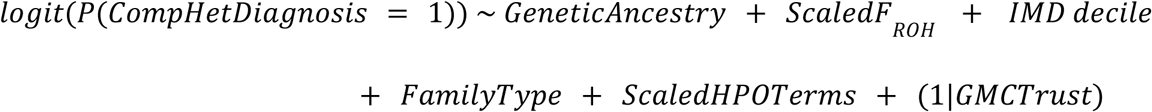

## RESULTS

### Recruitment bias and diagnostic yield across socioeconomic deprivation deciles

We observed a significant overrepresentation of DD participants from the most socioeconomically deprived areas; 12.7% of participants fell within the most deprived decile, compared with the 10% expected if DD prevalence were uniform across IMD deciles. (Binomial test, p = 3.9 x 10^-29^; Figure 1A). DD participants from less deprived areas were more likely to be recruited as a trio (Logistic regression: OR 1.06 per IMD decile, 95% CI 1.045-1.068, p=7.4x10^-24^; Figure 1A).

**Figure 1:**
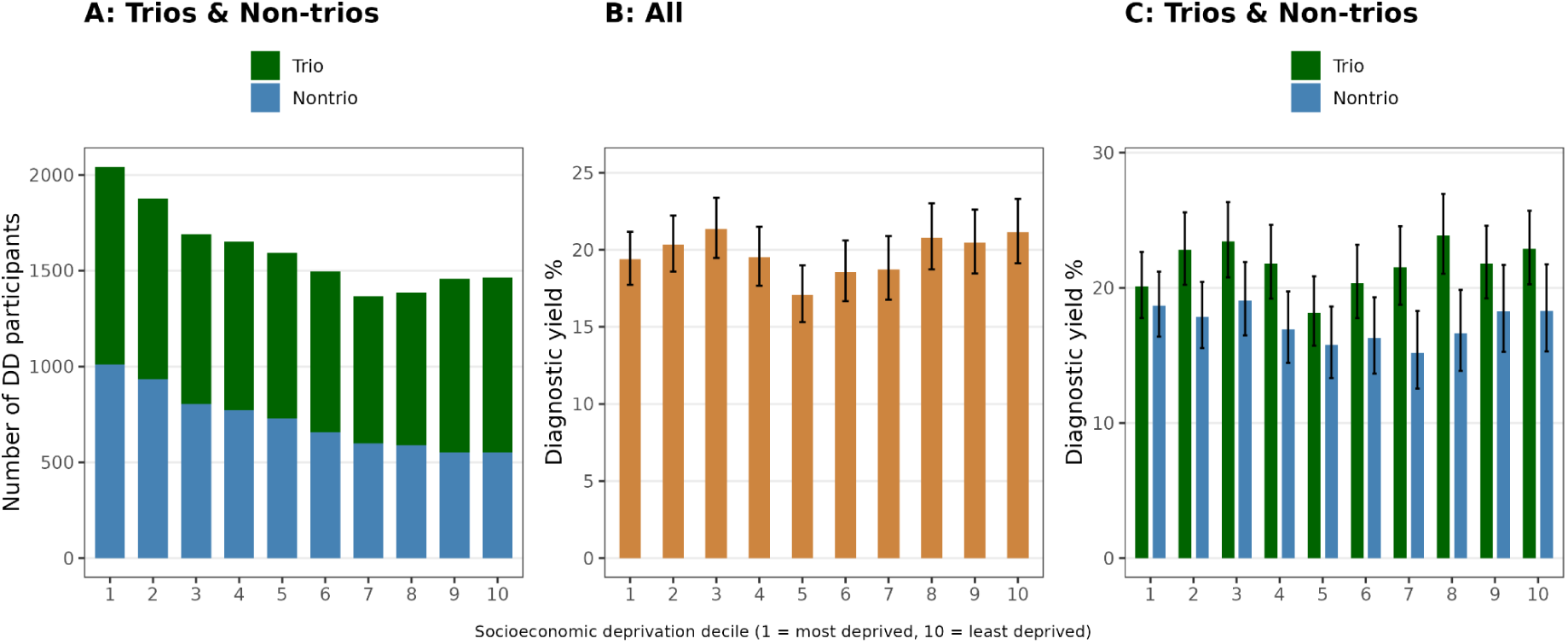
A) Recruitment of DD participants (N=16,025) as DD trios (N=8,823) and non-trios (N=7,202). B) Diagnostic yield across deciles in both DD trios (8,823) and DD non-trios (N=7,202) where N=1,910 DD trios and N=1,253 DD non-trios received a genetic diagnosis. C) Diagnostic yield across deciles in DD trios (N=8,823) and non-trios (N=7,202).

Overall diagnostic yield in DD participants was 20% and broadly equivalent across deciles (Logistic regression; p = 0.56; Figure 1B), with this pattern being similar within both trios and non-trios (logistic regression with interaction term; p=0.19; Figure 1C). However, the diagnostic yield was significantly higher in trios versus non-trios (trio 22% vs non-trio 17%; equality of proportions; p = 2.0 x 10^-11^).

### Mode of inheritance of diagnostic variants differs by socioeconomic deprivation

We investigated the proportions of inherited and *de novo* diagnostic variants in trios. We found that the proportion of *de novo* diagnostic variants in DD trios increases with decreasing socioeconomic deprivation (Logistic regression unadjusted for other covariates; OR 1.06 per IMD decile, 95% CI 1.03-1.08, p=7.0x10^-7^), while inherited diagnostic variants showed the opposite trend, where participants recruited from more deprived areas are more likely to carry diagnostic inherited variants rather than *de novo* (OR 0.94, 95% CI 0.92–0.97, p=3.1x10⁻^6^; Figure 2A). We observed that trios recruited from deprived areas were more likely to receive a homozygous diagnosis (OR 0.81 per IMD decile increase, 95% CI 0.77-0.85, p = 2.9x10^-18^; Figure 2B) ,and observed a similar pattern in non-trios (OR 0.90, 95% CI 0.85-0.95, p = 9.1x10^-5^; Figure 2C). In contrast, the proportion of trios with compound heterozygous diagnosis was not significantly different across deprivation deciles (Logistic regression unadjusted for other covariates, p = 0.11; Figure 2B) which was similar in non-trios (p = 0.054; Figure 2C). The proportion of inherited autosomal dominant variants in trios was consistent across deprivation deciles (OR 0.978 per IMD decile, 95% CI 0.933-1.026, p=0.37; Figure 2B).

**Figure 2:**
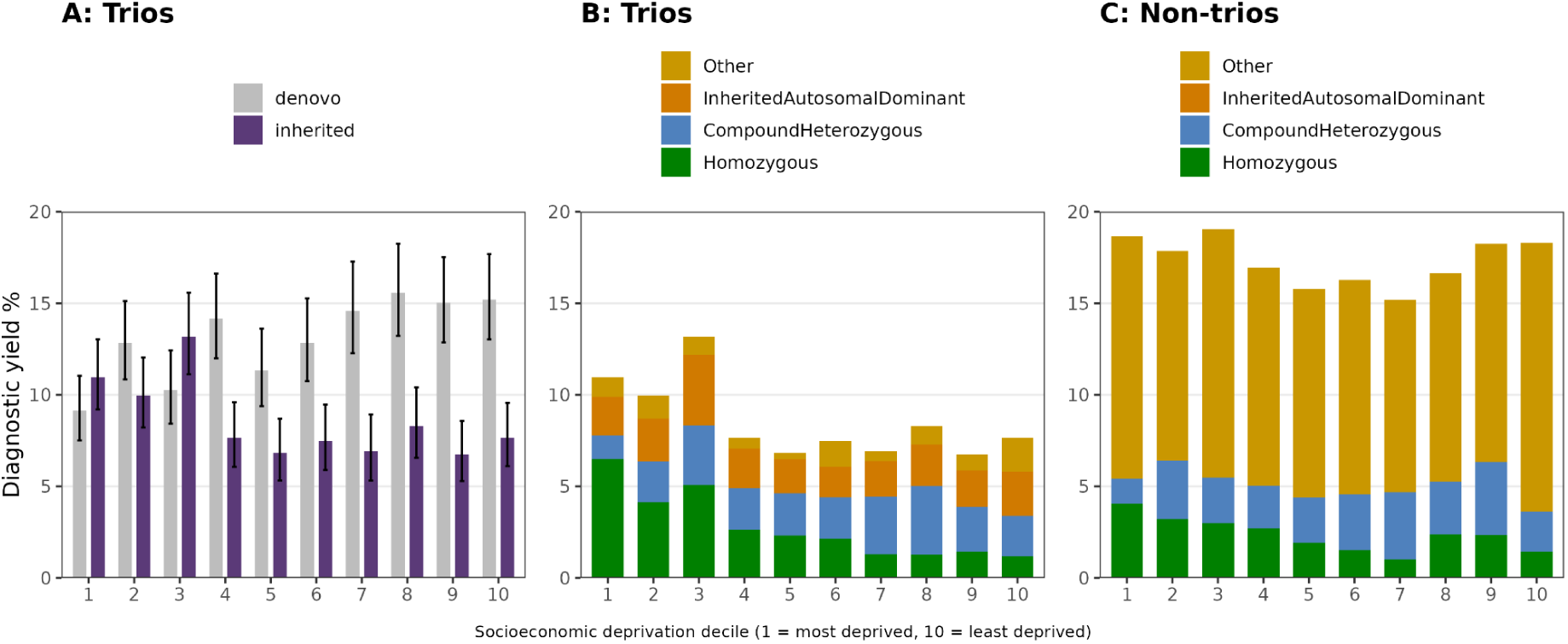
A) Diagnostic yield in DD trios (N=8,823) where N=1,910 DD trios received genetic diagnosis as *de novo* N=1,147 and inherited N=763. B) Diagnostic yield in DD trios (N=8,823) where N=763 DD trios received diagnostic inherited variants. C) Diagnostic yield in non-trios (N=7,202) where N=1,253 DD non-trios received diagnostic variants.

### Diagnostic yield varies by ancestry in trios across socioeconomic deprivation deciles

To assess whether the relationship between socioeconomic deprivation and diagnostic yield varied by ancestry, we focused on EUR and SAS, the two most common ancestry supergroups among DD participants. (Supplementary Figure 2). For analysis in this section we focused on trios (N=8,823; EUR N=6,504; SAS N= 1,108) to minimize potential confounding effects from the differences in recruitment of family type. We observed that SAS participants had a higher proportion of trios recruited compared to EUR ( EUR 0.54 vs SAS 0.63; equality of proportions; p = 1.2x 10^-13)^. We also observed an increasing proportion of SAS participants in more deprived deciles, with each decile increase toward less deprivation associated with 21% lower odds of SAS ancestry compared to EUR (Logistic regression: OR 0.79, 95% CI 0.77-0.80, p = 5.3 x 10^-123^; Figure 3A).

**Figure 3:**
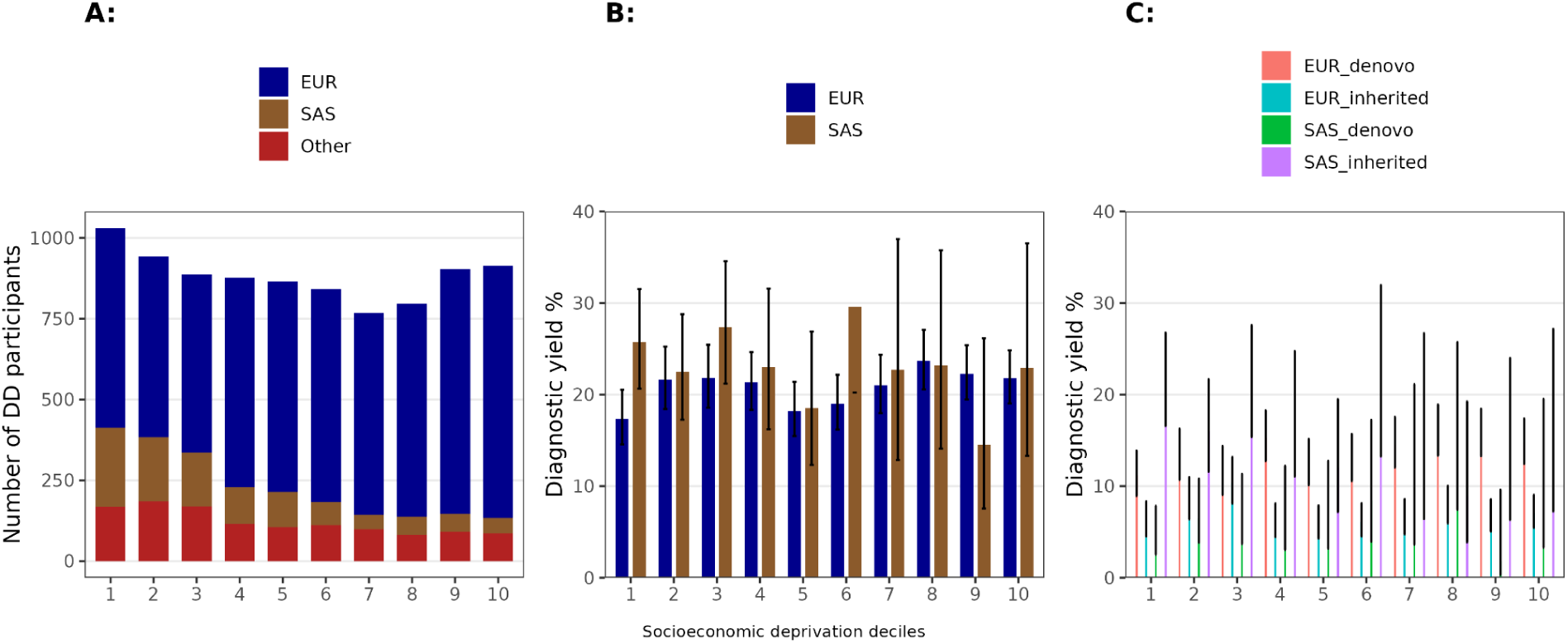
A) Ancestry distribution of N=8,823 DD parent-child trios. B) Diagnostic yield in DD trios of EUR ancestry(N=6,504) and SAS ancestry (N=1,108), where N=1,356 EUR and N= 263 SAS trios received genetic diagnosis (*de novo* and inherited). C) Diagnostic yield in DD trios of EUR ancestry (N=6,504) split by N=901 *de novo*, N=455 inherited genetic diagnosis. Diagnostic yield in DD trios of SAS ancestry (N=1,108) split by N=72 *de novo*, N=191 inherited genetic diagnosis.

We next assessed the diagnostic yield in DD trios of EUR and SAS ancestry and found it to be consistent across deprivation deciles in both ancestry groups (EUR: OR 1.02, 95% CI 1.00–1.04, p=0.051; SAS: OR 0.970, 95% CI 0.92–1.02, p=0.26; Figure 3B), with no significant interaction between IMD decile and ancestry (p=0.08). Despite similar diagnostic yield across all deciles, DD trios of EUR ancestry are more likely to receive a *de novo* diagnosis than SAS trios (13.9% vs 6.5%, p=1.7×10⁻¹¹), whereas SAS trios were more likely to receive an inherited diagnosis than EUR trios (17.2% vs 7.0%, p=2.3×10^-29^; Figure 3C).

Overall the proportion of homozygous diagnoses was significantly higher in SAS trios versus EUR trios (SAS 0.13 vs EUR 0.008; equality of proportions; p = 6.8 x 10^-125^); and the proportion of compound heterozygous diagnosis was significantly higher in EUR trios versus SAS trios (EUR 0.028 vs SAS 0.011; equality of proportions; p = 0.001). There was no clear trend in the proportion of homozygous diagnoses across deprivation deciles in EUR trios (OR 0.95 per IMD decile, 95% CI 0.86-1.04, p=0.26), whereas SAS trios showed nominally higher homozygous diagnostic rates in more deprived deciles (OR 0.92, 95% CI 0.86-0.99, p=0.02; Figure 4B). The proportion of compound heterozygous diagnoses was consistent across deprivation deciles for both ancestries (Logistic regression; EUR: p=0.50 ; SAS: p=0.18; Figure 4A, B).

**Figure 4:**
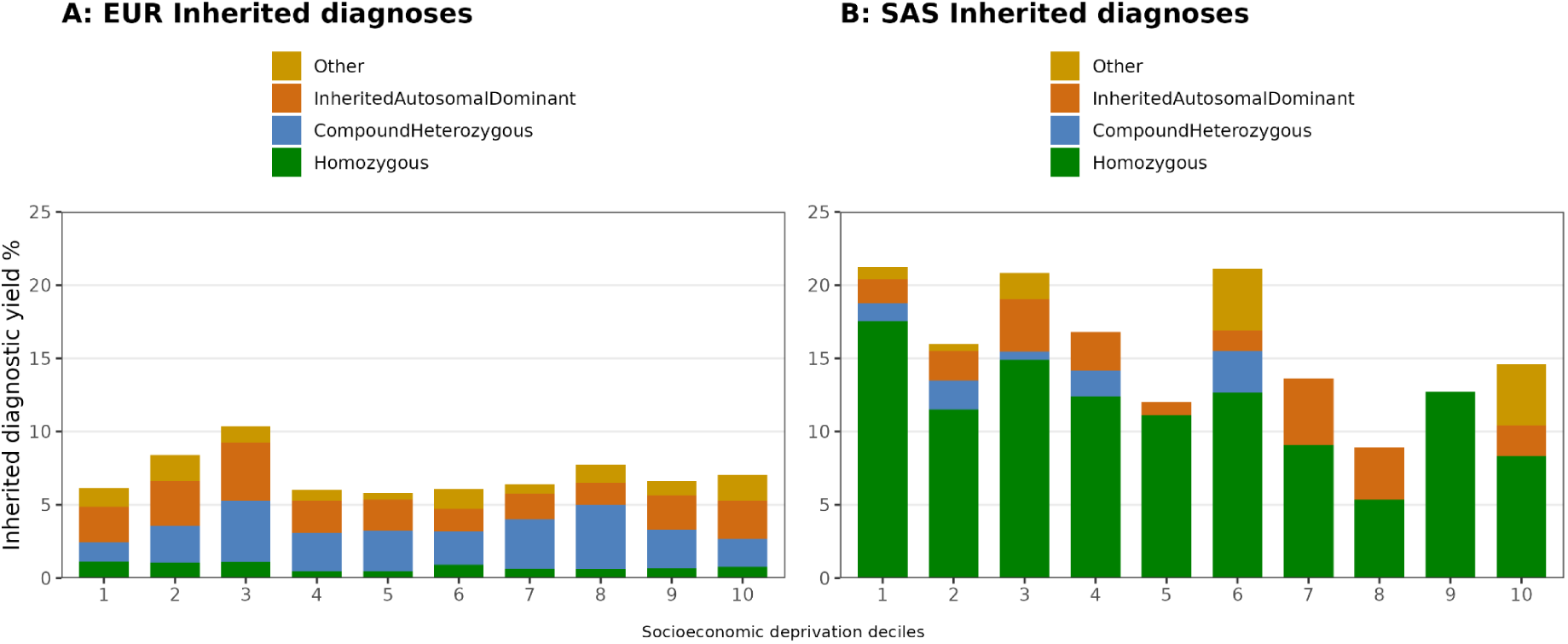
A) Inherited diagnostic yield in DD trios (N=6,504) of EUR ancestry where N=455 trios received inherited diagnostic variants. B) Inherited diagnostic yield in DD trios (N=1,108) of SAS ancestry where N=191 trios received inherited diagnostic variants.

### Factors driving *de novo* diagnoses

*De novo* diagnostic rates varied across socioeconomic deprivation deciles (Figure 2A), potentially reflecting differences in parental age at conception, which is known to be positively associated with the number of DNMs in offspring [21]. In DD participants recruited to the 100kGP, mean maternal and paternal ages at childbirth increase as deprivation decreases, with similar trends observed for participants with *de novo* and inherited diagnoses (maternal age +0.43 years per decile, 95% CI 0.39 - 0.46, p = 5.05 x 10^-101^ ; paternal age +0.32 year per decile, 95% CI 0.27 - 0.36, p = 4.26 x 10^-41^ ; Supplementary Figure 3). To quantify the contribution of parental age to *de novo* diagnostic yield, we analysed the subset of trios with genome-wide DNM calls (SNVs and INDELs). We first modelled the total number of genome-wide DNMs as a function of paternal age, maternal age, socioeconomic deprivation and genetic ancestry. Paternal and maternal age showed effect sizes consistent with the literature when considering both SNVs and INDELs (1.32 DNMs/year of paternal age, 95% CI 1.27-1.37,p < 10^-100^; 0.43 DNMs/year of maternal age, 95% CI 0.37-0.48, p = 1.3⨉10^-46)^[22,23]. IMD decile and SAS ancestry were not significantly associated with DNM count; the grouped Other ancestry category was nominally associated with a higher DNM count compared with EUR ancestry (0.80 additional DNMs, 95% CI 0.11–1.49; p = 0.023).

We then modelled the probability of *de novo* diagnosis accounting for the number of genome-wide DNMs, socioeconomic deprivation, genetic ancestry, autozygosity (F_ROH_), recruiting centre (GMC Trust) and the number of HPO terms recorded for the child (a proxy for phenotypic depth). Each additional DNM increased the odds of a *de novo* diagnosis by 1.4% (OR 1.014, 95% CI 1.009-1.018, p = 9.8⨉10^-10^), while each percentage point increase in F_ROH_ reduced the odds of a *de novo* diagnosis by 16% (OR 0.84, 95% CI 0.79-0.90, p = 5.1⨉10^-7^ ). For context, first cousin relatedness (F_ROH_ ≅ 0.0625) implies ∼66% lower odds of a *de novo* diagnosis, consistent with consanguinity shifting diagnoses towards recessive inheritance (Supplementary Figure 4). A higher number of recorded HPO terms was associated with an increased likelihood of de novo diagnosis, with each additional term corresponding to a 1.7% increase in the odds (OR 1.017, p = 2.2 × 10^-15^). After accounting for DNM burden, autozygosity, recruiting centre, number of HPO terms and genetic ancestry, decreasing socioeconomic deprivation was associated with an increased likelihood of *de novo* diagnosis (OR 1.04 per IMD decile, 95% CI 1.01-1.06, p = 0.003). Recruiting centre was included as a random effect and was associated with significant variation in *de novo* diagnostic yield (likelihood ratio test p=2.7×10⁻⁵).

However, inclusion of recruiting centre and phenotype depth did not materially attenuate the association between socioeconomic deprivation and de novo diagnosis. This association persisted when analyses were restricted to participants of European ancestry, when individuals with recessive diagnoses were excluded and after adjustment for participant age at recruitment. Its persistence after excluding recessive diagnoses reduces concern that the association was driven by collider bias arising from the greater contribution of recessive diagnoses in more deprived groups. Adjusting for other covariates, we estimated how many de novo diagnoses would be expected if all trios had the same diagnostic yield as those in the least deprived decile. The number of de novo diagnoses observed across the cohort was 12% lower than this estimate, corresponding to 143 fewer diagnoses. As de novo diagnoses can only be ascertained in trios, and trio recruitment is less likely in more deprived areas, conditioning on trio status may introduce selection bias if factors influencing trio recruitment are also associated with de novo diagnostic yield. To assess whether the observed deprivation association could partly reflect this differential trio recruitment rather than differences in underlying genetic architecture, we performed an IPW sensitivity analysis reweighting the trio sample to resemble the full DD cohort. The IPW estimate was consistent with the primary model (IPW OR 1.035, 95% CI 1.010-1.060 vs main model OR 1.036, 95% CI 1.012-1.061). Overall, DNM burden, which was strongly associated with parental age, was an important predictor of *de novo* diagnosis. However, participants from more deprived areas remained less likely to receive a *de novo* diagnosis after accounting for DNM burden, autozygosity, genetic ancestry, recruiting centre and phenotype depth, and this association was robust to sensitivity analyses addressing competing recessive diagnoses and differential trio recruitment.

### Factors driving homozygous recessive diagnoses in DD participants

Recessive diagnostic yield varied across socioeconomic deprivation deciles, with higher homozygous diagnostic yield observed among participants from more deprived areas, whereas compound heterozygous diagnoses are similar across deciles (Figure 2B,C). We found that autozygosity is higher in DD participants in most deprived areas (Supplementary Figure 5), suggesting an increased likelihood of receiving homozygous diagnosis (0.15 percentage decrease in F_ROH_ per IMD decile, p =3.6 x 10^-116^ ). High levels of autozygosity in these participants indicate parental consanguinity or relatedness.

To investigate which factors contribute to the observed variation in homozygous diagnostic yield, we modeled the likelihood of a homozygous diagnosis as a function of socioeconomic deprivation, genetic ancestry, autozygosity (F_ROH_), recruiting centre , the number of HPO terms recorded for the child and family type (trio vs non-trio). A non-linear specification of F_ROH_ provided a better fit and reduced residual confounding by autozygosity observed under a linear specification (Likelihood Ratio Test p = 1.1⨉10^-44);^ however, for interpretability we also report the linear approximation.

Homozygous diagnoses were significantly associated with autozygosity; a percentage point increase in F_ROH_ increased the odds by 18% (OR 1.177, 95% CI 1.15-1.20, p = 2.0⨉10^-48^). The level of autozygosity expected for offspring of first cousins (expected F_ROH_ = 0.0625) corresponds to a ∼2.8-fold increase in the odds of a homozygous diagnosis. Even with accounting for autozygosity, SAS genetic ancestry had ∼2-fold increase in odds compared to EUR (OR 2.03, 95% CI 1.42–2.89, p = 9.7 × 10^-5^); the grouped ‘Other’ ancestry category, comprising non-EUR/non-SAS and unassigned ancestries, was also associated with ∼1.7 fold increased odds compared to EUR(OR 1.73, 95% CI 1.21–2.46, p = 0.003). This ‘Other’ association was largely driven by individuals with unassigned ancestry, consistent with admixture and partial SAS genetic ancestry. The number of recorded HPO terms was inversely associated with homozygous diagnosis, with each additional term corresponding to a 1.5% reduction in the odds (OR 0.985, 95% CI 0.979–0.991, p = 1.2⨉10^-6^), this is in the opposite direction for the *de novo* diagnosis and could reflect phenotypically complex cases being enriched for non-recessive architectures. Recruiting centre was included as a random effect and was associated with variation in homozygous diagnostic yield (likelihood ratio test, p = 5.9⨉10^-5^). There was no significant association of IMD score (p=0.66) or family type (trio vs non-trio, p = 0.98). To evaluate whether de novo burden accounted for any of the observed variation, we restricted the analysis to trios and included DNM count. DNM count was not significantly associated with the likelihood of having a homozygous diagnosis, and the other coefficient estimates were comparable. We assessed multicollinearity using variance inflation factors; all VIFs were <1.2, indicating collinearity was negligible.

We tested whether a small set of genes or disease-specific recruitment explained the SAS effect by inspecting genes with homozygous diagnostic variants; most genes were observed once (SAS:152/193 ; EUR:55/74), which does not support gene-level clustering as an explanation. This ancestry effect may reflect additional components of background relatedness, including endogamy, that are not fully captured by F_ROH_ (Supplementary Figure 6). These results demonstrate that homozygous diagnoses were driven primarily by autozygosity and genetic ancestry; the apparent trend across socioeconomic deprivation deciles arises from their unequal representation across deciles.

The pattern of associations with compound heterozygous diagnoses differed from that observed for homozygous diagnoses. Autozygosity was negatively associated with the likelihood of a compound heterozygous diagnosis, consistent with increased homozygosity reducing the likelihood of observing two distinct pathogenic alleles in trans (OR 0.66, 95% CI 0.53–0.82, p = 2.3⨉10⁻⁴). The number of recorded HPO terms was also inversely associated with compound heterozygous diagnosis (OR 0.982 per additional term, 95% CI 0.976–0.988, p = 2.3×10⁻⁹). In contrast, genetic ancestry (SAS p = 0.22, Other p = 0.68) and socioeconomic deprivation (IMD) (p = 0.23) were not independently associated with compound heterozygous diagnosis, and family type was not associated (p = 0.77).

## DISCUSSION

We found that participants with rare developmental disorders in the 100kGP from the socioeconomically most deprived areas were overrepresented and less likely to be recruited as trios. This overrepresentation may partly reflect differences in underlying disease burden, since socioeconomic deprivation is consistently associated with higher rates of childhood disability and neurodevelopmental conditions[24,25]. Differential referral and research recruitment may also contribute. In the absence of reliable estimates of the prevalence of genetic developmental disorders across socioeconomic strata, it is not possible to determine how representation in the cohort relates to true population prevalence or to draw conclusions about recruitment patterns across deprivation groups.

Overall diagnostic yield in DD participants in the 100kGP was approximately 20% and broadly consistent across socioeconomic deprivation deciles. However, patterns differed when considering the mode of inheritance of the diagnostic variant. *De novo* diagnoses were more frequent in trios from less deprived areas, partly reflecting differences in parental age and DNM burden. Higher autozygosity was associated with a reduced likelihood of *de novo* diagnosis, consistent with ascertainment into a rare disease cohort in which increased autozygosity enriches for recessive condition. Nevertheless, decreasing socioeconomic deprivation remained associated with an increased likelihood of de novo diagnosis after accounting for DNM burden, autozygosity and genetic ancestry. This corresponds to ∼12% fewer de novo diagnoses in trios compared with that predicted under the yield observed in the least deprived decile.

In contrast, participants from more deprived areas were more likely to receive homozygous recessive diagnoses. This association was driven by differences in autozygosity (F_ROH_) and ancestry, rather than socioeconomic deprivation itself. While F_ROH_ accounted for a substantial proportion of the variance in the probability of receiving a homozygous diagnosis, we observed an additional effect of SAS ancestry after controlling for F_ROH_. This effect may also be due to shorter runs of homozygosity that are not captured in F_ROH_ estimation, alongside founder variants enriched in endogamous subgroups that increase the likelihood of recessive diagnosis, although we did not observe specific genes or variants driving the association. Differences in ascertainment between ancestries during recruitment could also play a role, as could biases in variant interpretation. Recurrent homozygous variants in populations with higher autozygosity may be more readily classified, though this may be offset by the underrepresentation of some ancestry groups in reference databases. This ancestral effect will need further investigation to disentangle, by incorporating larger and more diverse cohorts.

Our findings extend previous studies examining genetic and non-genetic factors associated with diagnostic yield. The DDD study reported that non-trio recruitment, African ancestry, and prematurity were each associated with a lower likelihood of receiving a genetic diagnosis[6]; within the 100kGP DD cohort, we observed a similar pattern of lower diagnostic yield in non-trios than trios, though we lacked power to examine African ancestry and did not assess prematurity. Overall diagnostic yield (41% in DDD vs. 20% in 100kGP) and the proportion of *de novo* diagnoses among trios (76% vs. 60%) also differed markedly between studies, likely reflecting differences in study design, recruitment, variant interpretation pipelines, data availability, and the criteria used to define diagnostic variants. Other discrepancies more likely reflect differences in analytical approach than underlying biology: DDD did not report an association between South Asian ancestry and overall yield, possibly reflecting their lack of stratification by mode of inheritance combined with adjustment for clinical, phenotypic severity, prenatal, and ancestral factors that may have attenuated ancestry-specific effects; similarly, DDD found autozygosity negatively associated with diagnosis however this was without stratifying by mode of inheritance.

The IMAGINE study found that diagnostic, dominantly inherited CNVs were more common among children living in the most socioeconomically deprived areas, and suggested that parental carrier status; potentially associated with mild cognitive impairment, may contribute to educational and social disadvantage[2]. In our analysis, we did not assess parental cognitive impairment, and we also do not observe an increase in dominant inherited diagnoses with increasing deprivation. This difference may partly reflect data differences between the studies, as our analysis is largely restricted to SNVs and small indels, with diagnostic CNVs, an important cause of dominant developmental disorders, not systematically captured. It may also reflect differences in cohort composition, as the IMAGINE study focused primarily on intellectual disability, whereas our cohort includes a broader spectrum of developmental disorders.

These findings have implications for genomic medicine services seeking to maximise equitable access. Similar overall diagnostic yield across socioeconomic groups should not necessarily be interpreted as evidence of equity, as it may mask differences in family recruitment and in the types of diagnoses made. Services should therefore monitor referral, family structure, completion of genomic testing, phenotypic data collection and diagnostic outcomes by socioeconomic position and ancestry, rather than overall diagnostic yield alone. The lower rate of trio recruitment in more deprived areas warrants further investigation, but may not solely reflect barriers to parental participation. Clinical suspicion about the likely mode of inheritance could influence the family structure selected for testing. Prospective recording of whether parental samples were requested, and why they were unavailable or considered unnecessary, would help distinguish differences in clinical testing strategy from barriers to trio participation. Where such barriers are confirmed, service delivery changes may help. Locating genetic counselling clinics closer to families’ homes, for example, has been shown to improve referral and attendance among more socioeconomically deprived populations in other paediatric genetics services[26].

This study has several limitations. Although the 100kGP recruited participants from across England, participants are not necessarily an unbiased representation of the wider patient population, for example in terms of demographic and ancestry distribution. Socioeconomic deprivation was measured using IMD, an area-level measure of neighbourhood deprivation rather than an individual-level measure of socioeconomic position. As such, IMD may not fully capture the socioeconomic circumstances of individual participants or families, and observed associations may reflect contextual or area-level effects rather than individual-level deprivation. Because de novo diagnoses can only be ascertained in trios, and trios are less common among participants from more deprived areas, our de novo analysis is restricted to a group that is not uniformly spread across deprivation levels; conditioning on trio status could therefore introduce selection bias if the same factors influence both trio recruitment and de novo diagnostic yield. Inverse probability weighting, reweighting the trio sample to resemble the full DD cohort, gave a consistent association between deprivation and de novo yield, though this can only account for measured confounders of trio selection, unmeasured factors such as parental availability or logistical barriers to attending clinic as a family may still contribute. More broadly, as analyses are restricted to participants recruited into 100kGP, selection at the recruitment stage could also influence observed associations if recruitment was jointly influenced by socioeconomic and clinical factors related to diagnostic yield. DD participants in 100kGP also have a predominantly European genetic ancestry, resulting in small sample sizes for participants with non-European ancestry. Moreover, this study examines diagnostic yield in participants recruited through a research setting; future analyses in patients enrolled via the NHS Genomic Medicine Service may reveal different diagnostic yield patterns. We did not directly investigate the mechanisms underlying the observed association between socioeconomic deprivation and reduced likelihood of *de novo* diagnosis; further work will be required to explore potential contributors, such as differences in phenotypic depth, completeness of clinical data, access to specialist follow-up, or downstream variant interpretation. We did not explore other non-genetic effects that may impact diagnostic yield including environmental data such as gestational age, antenatal factors, gestational duration and birthweight. Lastly, this analysis did not include CNVs or structural variants, which are known to have a substantial contribution to rare developmental disorders.

These patterns were observed within a research study in England’s publicly funded healthcare system. It is uncertain whether they would generalise to routine genomic services or other healthcare models. Evidence from the USA suggests that socioeconomic inequalities can arise before specialist assessment[27], highlighting the importance of examining the full diagnostic pathway. Comparable studies across healthcare systems are needed to distinguish consistent patterns from those arising through local referral, recruitment and testing practices. Addressing these questions will require linkage of genomic and clinical data to routinely collected health records, which enabled socioeconomic deprivation to be examined in this study. Extending such linkage to individual-level socioeconomic measures and more detailed information on referral, phenotyping, parental participation and downstream clinical follow-up would enable genomic medicine services to monitor equity throughout the diagnostic pathway.

## CONCLUSIONS

Overall diagnostic yield was similar across socioeconomic deprivation deciles, but this masked differences in trio recruitment and in the mode of inheritance of diagnostic variants. Assessments of equity in genomic medicine should therefore extend beyond overall diagnostic yield to consider recruitment, family structure, phenotyping, ancestry and diagnosis type. Determining whether these patterns persist in routine genomic medicine services and other healthcare systems, and identifying where intervention may be needed, will require linking genomics data with routinely collected health and sociodemographic records.

## Supporting information

Lay summary and FAQ

## Data Availability

Data from the National Genomic Research Library (NGRL) used in this research are available within the secure Genomics England Research Environment. Access to NGRL data is restricted to adhere to consent requirements and protect participant privacy. Data used in this research include genomic, clinical and associated HES data.
Access to NGRL data is provided to approved researchers who are members of the Genomics England Research Network, subject to institutional access agreements and research project approval under participant-led governance.

https://www.genomicsengland.co.uk/research.

## ABBREVIATIONS

100kGP: 100,000 Genomes Project
ACGS: Association for Clinical Genomic Science
ACMG: American College of Medical Genetics and Genomics
AFR: African ancestry
AMR: Admixed American ancestry
CI: Confidence interval
CNV: Copy number variant
DD: Developmental disorder
DDD: Deciphering Developmental Disorders
DNM: De novo mutation
EAS: East Asian ancestry
EUR: European ancestry
FROH: Fraction of the genome in runs of homozygosity
GAM: Generalised additive model
GLM: Generalised linear model
GMC: Genomic Medicine Centre
GRCh38: Genome Reference Consortium human genome build 38
HES: Hospital Episode Statistics
HPO: Human Phenotype Ontology
IMD: Index of Multiple Deprivation
INDEL: Insertion/deletion
IPW: Inverse probability weighting
LSOA: Lower Layer Super Output Area
NGRL: National Genomic Research Library
NHS: National Health Service
OR: Odds ratio
PCA: Principal component analysis
REML: Restricted maximum likelihood
ROH: Runs of homozygosity
SAS: South Asian ancestry
SD: Standard deviation
SNP: Single nucleotide polymorphism
SNV: Single nucleotide variant
VCF: Variant Call Format
VIF: Variance inflation factor

## DECLARATIONS

### Ethics approval and consent to participate

The 100,000 Genomes Project received ethical approval from the East of England–Cambridge South Research Ethics Committee (14/EE/1112). The National Genomic Research Library received ethical approval from the East of England–Cambridge Central Research Ethics Committee (20/EE/0035). Informed consent was obtained from participants or their parents or legal guardians, as appropriate. This study analysed de-identified data within the Genomics England Research Environment under approved research project RR734.

### Consent for publication

Not applicable.

### Availability of data and materials

Data from the National Genomic Research Library (NGRL) used in this research are available within the secure Genomics England Research Environment. Access to NGRL data is restricted to adhere to consent requirements and protect participant privacy. Data used in this research include genomic, clinical and associated HES data.

Access to NGRL data is provided to approved researchers who are members of the Genomics England Research Network, subject to institutional access agreements and research project approval under participant-led governance. For more information on data access, visit: https://www.genomicsengland.co.uk/research.

### Authors’ contributions

MH conceived the study design. SA, JK, and SL performed the analysis and wrote the initial draft. TM assisted with data preparation. HM critically reviewed the draft and provided constructive comments and suggestions. SL provided guidance and oversight throughout the study. All authors reviewed and approved the final manuscript.

## Acknowledgements

We gratefully acknowledge the participants of the National Genomic Research Library (NGRL), whose contributions made this research possible. Secure access to the NGRL under project ID RR734 was provided by Genomics England, which delivers the NGRL in partnership with NHS England, and is wholly owned by the UK Department of Health and Social Care. The NGRL contains participants’ health data collected by the NHS as part of their care, along with samples and data from their participation in research, for which fully informed consent has been obtained. This includes genomic and clinical data provided through the NHS Genomic Medicine Service, as well as data obtained through research studies, including the 100,000 Genomes Project and the Generation Study, both of which are delivered in partnership with the NHS, and from other research cohorts involving external collaborators We thank Patrick Campbell, Caroline Wright and Helen Firth for helpful comments on the manuscript. We thank Adam Clatworthy for his comments and suggestions for the Lay Summary.

