## Supplemental Figures and Tables for "Disentangling associations between socioeconomic deprivation and genetic diagnosis in rare developmental conditions in the 100,000 Genomes Project"

### SUPPLEMENTARY MATERIAL

| Deprivation decile number | Deprivation decile meaning |
| --- | --- |
| Decile 1 (Most deprived) | Most deprived 10% |
| Decile 2 | More deprived 10–20% |
| Decile 3 | More deprived 20–30% |
| Decile 4 | More deprived 30–40% |
| Decile 5 | More deprived 40–50% |
| Decile 6 | Less deprived 40–50% |
| Decile 7 | Less deprived 30–40% |
| Decile 8 | Less deprived 20–30% |
| Decile 9 | Less deprived 10–20% |
| Decile 10 (Least deprived) | Least deprived 10% |

**Supplementary Table 1: Index of Multiple Deprivation (IMD) deciles.** IMD ranks Lower Layer Super Output Areas (LSOAs) in England by relative deprivation across seven domains: income; employment; health deprivation and disability; education, skills and training; barriers to housing and services; living environment; and crime. Decile 1 is the most deprived 10% of LSOAs and decile 10 the least deprived 10%. For each participant, the decile was taken from the Hospital Episode Statistics record closest to the 100kGP registration date. Deciles reflect area-level, not individual-level, deprivation.

| Mode of inheritance | Number of diagnostic variants in trios | Number of trios with diagnostic variants | Number of diagnostic variants in non-trios | Number of non-trios with diagnostic variants |
| --- | --- | --- | --- | --- |
| *de novo* | 1,158 | 1,147 | - | - |
| Compound heterozygous | 422 | 218 | 376 | 193 |
| Homozygous | 261 | 256 | 185 | 181 |
| Inherited autosomal dominant | 204 | 200 | - | - |
| Other | 89 | 89 | 892 | 879 |

**Supplementary Table 2: Number of diagnostic variants and participants by mode of inheritance in DD trios (N=8,823) and non-trios (N=7,202).** Diagnostic variants are SNVs and indels classified as pathogenic or likely pathogenic (ACMG/ACGS) in families whose case was reported as fully or partially solved. Participants assigned to more than one diagnostic category were excluded. Compound heterozygous diagnoses involve two variants per proband, so variant counts exceed participant counts. De novo and inherited autosomal dominant categories cannot be assigned without both parental genotypes and are therefore not given for non-trios. In trios, "Other" includes imprinted, monoallelic X-linked hemizygous and monoallelic X-linked heterozygous variants. In non-trios, "Other" includes monoallelic X-linked hemizygous and heterozygous variants and variants of unknown inheritance due to missing parental genotypes.

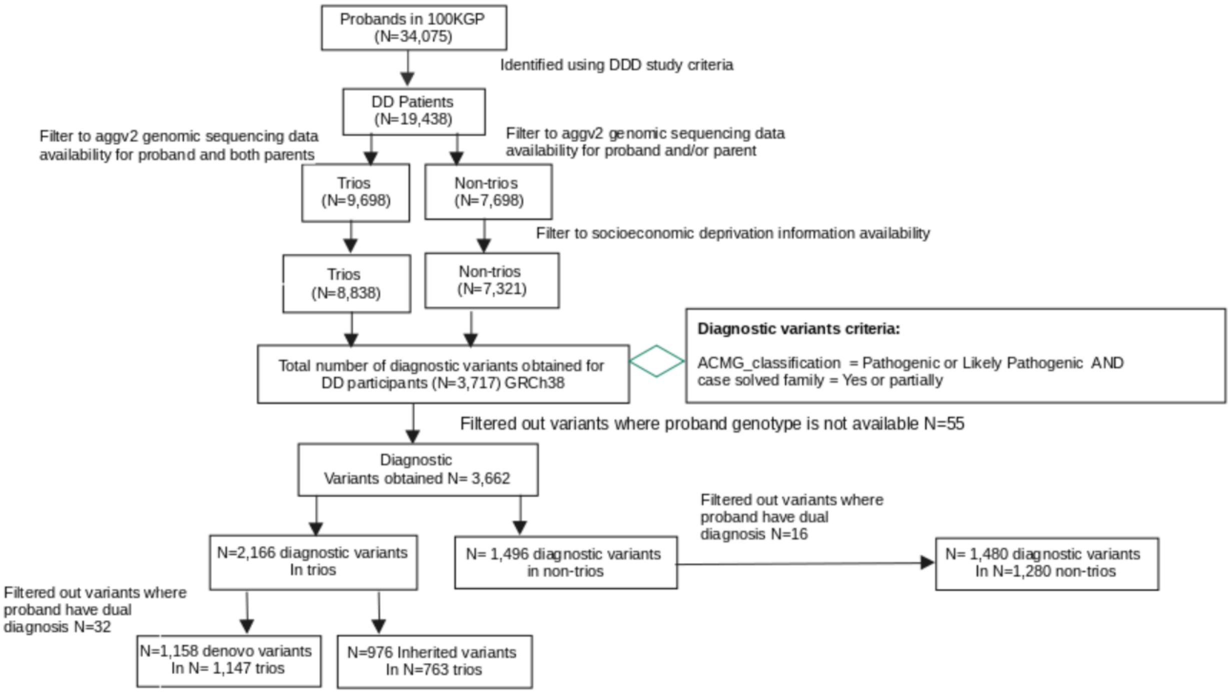


**Supplementary Figure 1: Flowchart of participant selection and diagnostic variant extraction.** DD participants were identified among 34,075 rare disease probands in 100kGP using DDD study phenotype criteria (see Methods). Trios had aggV2 genome data for the proband and both parents. Non-trios had data for the proband and one parent (duos) or the proband alone (singletons). Participants were then restricted to those with an IMD decile available. Diagnostic variants were defined as pathogenic or likely pathogenic in solved or partially solved cases. The final cohort was 8,823 trios and 7,202 non-trios.

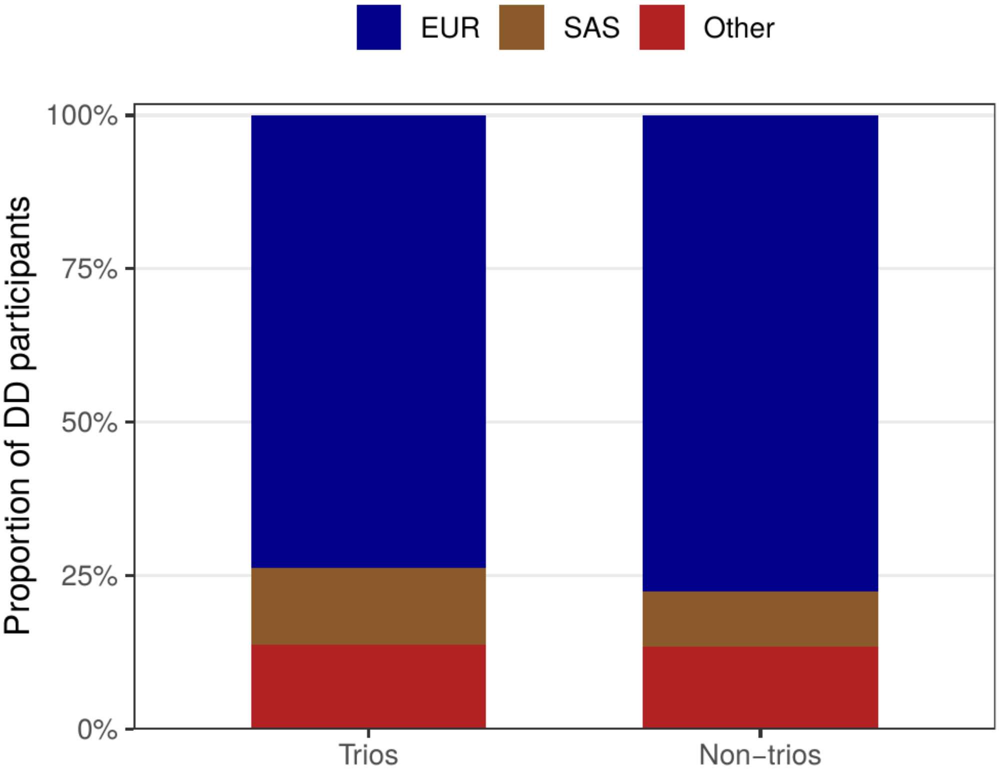


**Supplementary Figure 2: Proportion of genetic ancestries by family type in DD participants.** The figure shows the proportion of DD trios (N=8,823) and non-trios (N=7,202) with European (EUR) or South Asian (SAS) genetic ancestry, assigned at probability >0.8. "Other" includes African, East Asian and Admixed American ancestry and participants with unassigned ancestry.

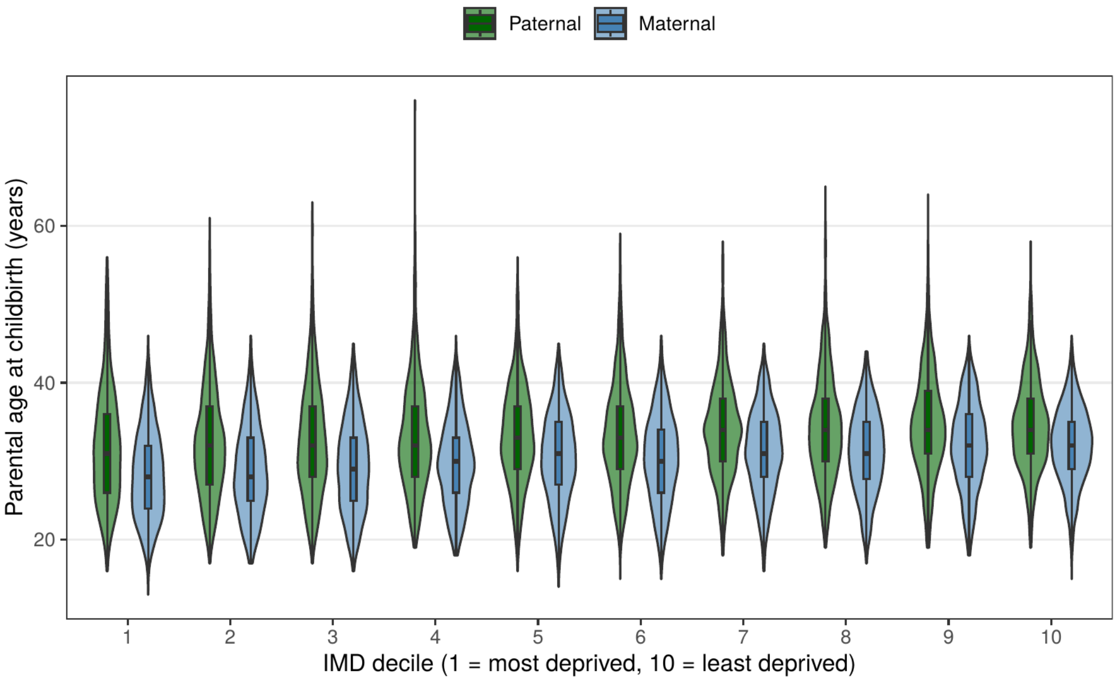


**Supplementary Figure 3: Parental age at childbirth in DD trios by IMD decile.** Violin plots show paternal (green) and maternal (blue) age at the child's birth across IMD deciles, from 1 (most deprived) to 10 (least deprived). Inner boxes show the median and interquartile range. N=8,823 trios.

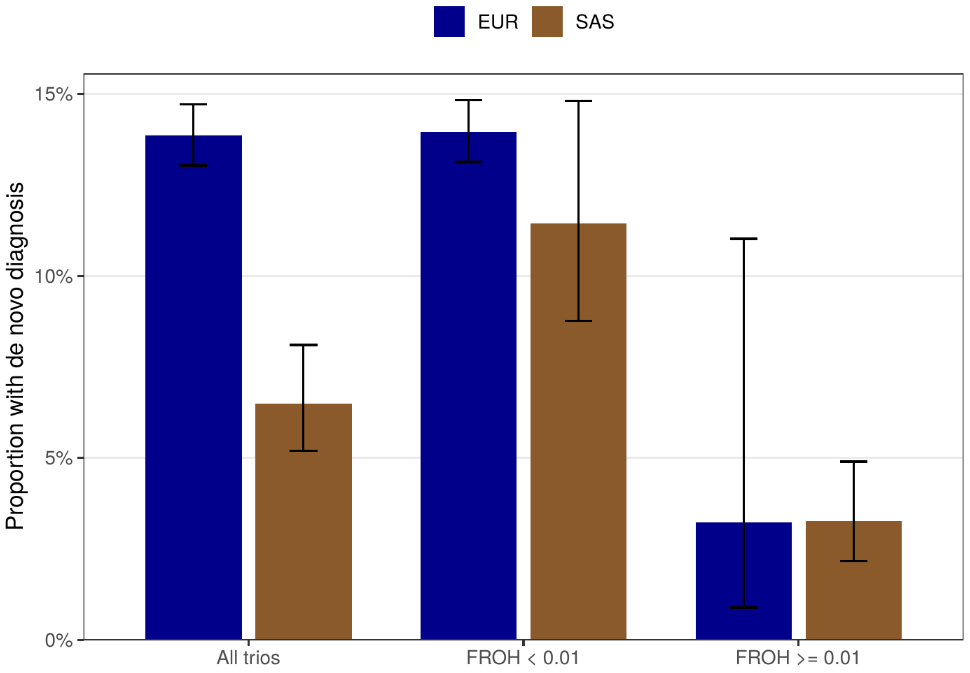


**Supplementary Figure 4: De novo diagnostic yield by autozygosity and genetic ancestry.** The figure shows the proportion of EUR and SAS DD trios with a de novo diagnosis, overall and stratified by FROH $< 0.01$ and FROH $\geq 0.01$. Error bars show 95% Wilson confidence intervals. EUR all 6,504, FROH $< 0.01$ 6,420, FROH $\geq 0.01$ 62; SAS all 1,108, FROH $< 0.01$ 428, FROH $\geq 0.01$ 673.

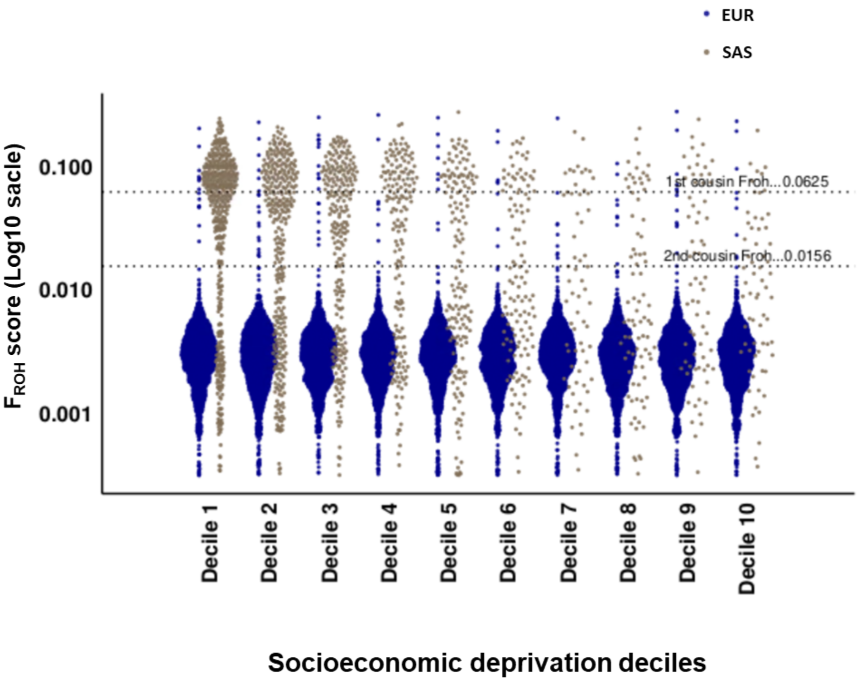


**Supplementary Figure 5: Autozygosity ($F_{ROH}$) by IMD decile and genetic ancestry.** Each point is one DD participant of EUR (blue) or SAS (brown) ancestry, showing the fraction of the genome in runs of homozygosity >1 Mb ($F_{ROH}$, log10 scale) across IMD deciles. Dotted lines mark the $F_{ROH}$ expected for offspring of first cousins (0.0625) and second cousins (0.0156). All EUR (N=12,051) and SAS (N=1,739) DD participants with non-missing FROH, including trios and non-trios.

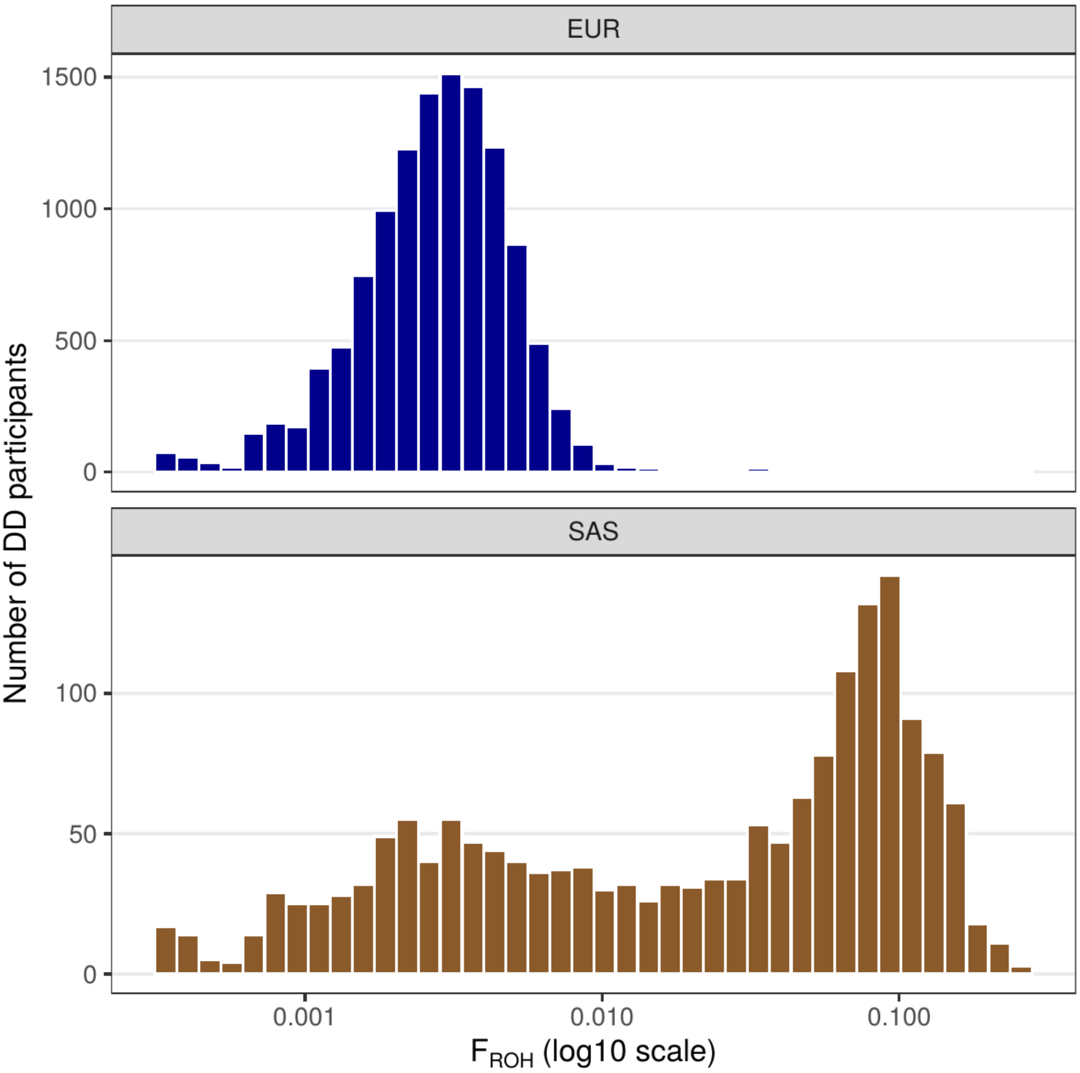


**Supplementary Figure 6: Distribution of FROH by genetic ancestry.** Histograms show FROH (log10 scale) in DD participants of EUR and SAS ancestry. All EUR (N=12,051) and SAS (N=1,739) DD participants with non-missing FROH, including trios and non-trios.
