## Supplementary material for "Disentangling associations between socioeconomic deprivation and genetic diagnosis in rare developmental conditions in the 100,000 Genomes Project": Lay summary and FAQ

### Lay summary of and frequently asked questions about the paper

*This document was written primarily by Sarah Lindsay, with input from other authors of the paper, and from Adam Clatworthy, a member of the Genomics England Participant Panel.*

**Note to readers:** Part 1 gives a brief summary of the results in simple terms. It is available in an “Easy Read” version and a slightly more technical version. Part 2 (Frequently Asked Questions) gives more detailed information about the paper in lay language, aimed at people such as science journalists, participant panel members, or others with a similar level of background knowledge.

**If you are a parent or relative of a child with a rare developmental disorder and want to know what this study means for your child and your family, please see Question 21.**

---

#### Part 1: Lay summary

##### EasyRead version

Rare developmental disorders are conditions that affect how a child’s brain grows and develops. They often cause learning difficulties. Most of the time, these conditions are caused by a change in a person’s DNA; their body’s instruction book.

The 100,000 Genomes Project is a study that looks at the DNA of people with rare conditions, including children with developmental disorders, to try to find the genetic cause and give families an answer (“a diagnosis”).

In this study, we wanted to find out whether the area a family lives in, specifically, how deprived that *area* is (based on things like local income levels, employment, and housing), makes any difference to whether a child gets a diagnosis, and what kind of diagnosis they get. This is a measure of the *area*, not a judgement about any individual person or family living there.

We looked at genetic and health information from over 16,000 children with rare developmental disorders and their families.

We found:

- Children from more deprived areas made up a bigger share of the children in this study than we’d expect just based on population size. This doesn’t necessarily mean the condition itself is more common in more deprived areas, it could also be because children from more deprived areas were more likely to be referred or recruited into the study in the first place. This study can’t tell us which of these explanations is right (see Question 10).

- Overall, about **1 in 5** children got a genetic diagnosis, and this was **about the same** no matter how deprived their area was.
- But **how** children were diagnosed was different. Children from less deprived areas were more likely to have a diagnosis caused by a brand-new (not inherited) DNA change. Children from more deprived areas were more likely to have a diagnosis caused by a DNA change inherited from both parents. Usually, each parent carries just one copy of this change and is not affected themselves; it's only when a child inherits a copy from both parents that it causes the condition.
- Some of this difference is because families from less deprived areas were more likely to be tested together as a full family (child and both parents), which makes it easier to spot brand-new DNA changes.
- Some of the difference is also linked to parents’ age, and to family relatedness (see Question 12), and to ancestry (see Question 16); not to deprivation “causing” a different kind of DNA change. It’s also possible that the way families were recruited into the study has exaggerated some of these patterns (see Question 15).
- Even after taking all of this into account, children from more deprived areas were still somewhat less likely to get a “brand-new DNA change” diagnosis than we would expect. We don’t fully know why. When we tried to correct for differences in which families were tested as a full trio, the gap remained, but our correction can't account for everything. The reasons why some families are tested as a full trio and others aren't could include many different things (for example, whether both parents are available or involved), so we can't say how, or whether, this could be changed.

This research does not tell us anything about any individual child or family. It describes patterns across thousands of people. It helps researchers and the NHS better understand where differences in diagnosis arise, as a first step toward working out whether, and how, genetic diagnosis could be made fairer for everyone.

#### Lay summary in slightly more technical language

Rare developmental disorders affect brain growth and development in childhood, and often cause learning difficulties, delayed speech, or seizures.They are usually thought to be caused by a rare genetic variant, although in many children the specific variant responsible hasn't yet been identified (see Question 2). Projects such as the 100,000 Genomes Project (100kGP) sequence the DNA of participants with rare conditions, and their family members where possible, in order to identify the genetic cause of their condition (a “genetic diagnosis”).

Socioeconomic deprivation of an area is known to be linked with poorer average health outcomes and greater difficulty accessing healthcare more broadly, but its relationship with genetic diagnosis specifically has not been well studied. In this study, we analysed data from

16,025 participants with rare developmental disorders in the 100kGP, using the Index of Multiple Deprivation (IMD), a standard measure for England of relative deprivation of the *area* someone lives in, not of that individual or family’s own personal circumstances, alongside their genetic and clinical information.

We found that participants from the most deprived areas were over-represented in this cohort relative to what we'd expect if the condition were equally common across all levels of deprivation. Participants from less deprived areas were more likely to be recruited as a “trio” (the affected child plus both parents), which is the recruitment pattern best able to detect *de novo* variants (new genetic changes not present in either parent).

Overall, about 20% of participants received a genetic diagnosis, and this rate was similar across all levels of deprivation. However, the *type* of diagnosis differed: participants from less deprived areas were more likely to receive a diagnosis due to a de novo variant, while participants from more deprived areas were more likely to receive a diagnosis due to an inherited variant present in both copies of a gene (a “homozygous” diagnosis, one copy inherited from each parent, with each parent typically carrying a single copy and being unaffected themselves).

We found that several factors help explain this pattern, including parental age at the time of childbirth (children of older parents tend to have more de novo variants, since new mutations accumulate with parental age and are passed on at conception), the degree of genetic relatedness between a child’s parents (see Question 12), and genetic ancestry (see Question 16). However, even after accounting for these factors, children from more deprived areas remained somewhat less likely to receive a de novo diagnosis than expected, corresponding to an estimated ~12% fewer de novo diagnoses than would be expected if diagnostic yield matched that of the least deprived group. We don't yet know what fully explains this residual gap. Differences in trio recruitment across deprivation levels might play a part, but even when we tried to correct for this in our analysis, the gap didn't go away, suggesting other factors are also involved; these could include things we couldn't directly measure, such as access to follow-up care or how thoroughly children were assessed clinically (we included a rough measure of how much clinical detail was recorded, but this may not fully capture these differences). We also can't identify the underlying reasons why trio recruitment itself differs by deprivation, which could include a range of factors (for example, whether both parents are available or willing to take part), so we are cautious about speculating on what might address this; future research directly asking families about referral experiences could help clarify this. It's also possible that the way families come to be referred into the study in the first place differs by deprivation in ways connected to diagnosis, and we can't rule this out either. We also cannot rule out that clinically-driven recruitment patterns exaggerated some of the associations we observed, rather than these purely reflecting underlying biology (see Question 15)

This research describes population-level statistical patterns and cannot be used to draw conclusions about any individual child or family. It is intended to help identify where changes to recruitment, referral, or testing practices could help make genetic diagnosis more equitable.

---

### Part 2: Frequently asked questions

#### Section 1: Background

**1. What causes rare developmental disorders?** Most rare developmental disorders are caused by a rare genetic variant. This can be a *de novo* variant, a new change that arose in the child and is not present in either parent, or an *inherited* variant passed down from one or both parents. Environmental factors, such as premature birth, can also play a role in some cases, though this study focuses on genetic factors.

**2. What is a “genetic diagnosis” and why does it matter?** A genetic diagnosis means researchers or clinicians have identified the specific DNA change responsible for a person’s condition. Many families find this helpful, both for understanding their child’s condition and for practical or medical reasons, such as informing future family planning or connecting with others who have the same condition.

**3. What is the 100,000 Genomes Project?** The 100,000 Genomes Project (100kGP) is a UK initiative that sequenced the DNA of tens of thousands of people with rare conditions (and cancer), along with family members where available, to help identify the genetic causes of their conditions.

**4. What do we mean by “socioeconomic deprivation” in this study?** We used the Index of Multiple Deprivation (IMD), an official government measure for England that ranks small geographic areas according to income, employment, education, health, crime, housing, and living environment. It is a measure of the *area* someone lives in, not a measure of any individual person’s or family’s personal financial circumstances.

**5. What was already known before this study?** Previous research (the Deciphering Developmental Disorders study) showed that being tested as a trio (child and both parents) increases the chance of a genetic diagnosis, and that some other factors, such as premature birth and increased relatedness between parents, are linked to lower diagnosis rates. However, that research didn’t look at socioeconomic deprivation. Separately, other studies had suggested links between deprivation and access to genetic services, but the relationship between deprivation and diagnostic outcomes specifically was not well understood.

#### Section 2: About this study

**6. Who conducted this study and why?** We are a group of researchers interested in making sure that genetic diagnosis is fair and accessible to everyone, regardless of their background. We wanted to understand whether, and how, socioeconomic deprivation relates to the chance of receiving a genetic diagnosis, and the type of diagnosis received, for children with rare developmental disorders.

**7. What data did you use?** We used data from 16,025 participants with rare developmental disorders recruited to the 100,000 Genomes Project, along with information on the socioeconomic deprivation of the area where each participant lived (using IMD), their genetic ancestry, and details of any diagnostic genetic variant identified for them.

**8. How did you decide who counted as having a “rare developmental disorder” for this study?** We used a set of standard clinical terms (from the Human Phenotype Ontology) that describe common features of developmental disorders, such as developmental delay, delayed speech, small head size, seizures, and autistic behaviour. Participants recruited to the 100kGP with these features, or recruited under a specific “neurodevelopmental disorders” category, were included.

#### Section 3: What we found

**9. Are children with rare developmental disorders from more deprived areas over- or under-represented in this study?** Over-represented, relative to their share of the general population. About 12.7% of participants lived in the most deprived tenth of areas in England, compared with the 10% we’d expect based on population size alone if participation in the study were unrelated to deprivation. This tells us about representation *within this study*, not about how common the condition truly is in the population; see Question 10 for why we can’t distinguish between these explanations.

**10. Why might that be?** We can’t say for certain from this study. It may partly reflect the fact that socioeconomic deprivation is linked to higher rates of childhood impairments and developmental conditions more broadly (for reasons that are themselves not fully understood, and may include factors like environmental exposures or access to antenatal care). It could also reflect patterns in referral or research recruitment. We don’t have reliable data on how common these conditions truly are across different levels of deprivation in the general population, so we can’t say how closely the study reflects the true picture.

**11. Were children from more or less deprived areas more likely to get a genetic diagnosis overall?** There was no meaningful difference; about 1 in 5 participants (20%) received a diagnosis, and this was broadly similar across all levels of deprivation.

**12. If overall diagnosis rates were the same, what *did* differ?** The *type* of diagnosis differed. Specifically: - Children from **less** deprived areas were more likely to receive a diagnosis caused by a **de novo** variant (a new genetic change not present in either parent). - Children from **more** deprived areas were more likely to receive a diagnosis caused by an **inherited, homozygous** variant (the same genetic change inherited from both parents, with each parent typically carrying one copy and being unaffected themselves).

We found two key contributors to this pattern: **Trio testing**: children from less deprived areas were more likely to be tested alongside both parents, which makes it much easier to detect de novo variants. This partly reflects who was more likely to be recruited as a trio, rather than a biological difference. **Parental age**: on average, parents from less deprived areas were slightly older at childbirth, and older parents tend to pass on slightly more de novo genetic changes. We also found that families with a homozygous diagnosis had, on average, higher levels of “autozygosity”, a measure of how closely related a person’s parents are to one another. This is explained further in Question 13.

**13. What is “autozygosity” and why does it show up in this study?** When two parents are closely biologically related (for example, first or second cousins), their child has a higher-than-average chance of inheriting the *same* copy of a gene from both parents. This is called autozygosity. It increases the chance that a child will inherit two copies of a rare,condition-causing genetic variant; the kind of variant that causes a “homozygous” diagnosis. In our study, participants with a homozygous diagnosis tended to have higher autozygosity, and this, rather than deprivation itself, was the main factor linked to homozygous diagnoses. Being related to one's partner is a personal and cultural matter on which this study makes no judgement. Our interest here is purely in understanding the genetic consequences of relatedness for diagnosis, in the same way that parental age is relevant to de novo diagnoses.

**14. Does socioeconomic deprivation itself cause more homozygous diagnoses?** No: when we accounted for autozygosity, genetic ancestry, and other factors directly, socioeconomic deprivation itself was not independently linked to the chance of a homozygous diagnosis. The pattern we saw earlier, more homozygous diagnoses in more deprived areas, appears to arise because autozygosity and certain ancestries happen to be unevenly distributed across deprivation levels in this dataset, not because deprivation itself changes how genes are inherited.

**15. Could the way participants were recruited into the study have exaggerated some of these patterns; for example, could recruitment have specifically sought out families likely to have a homozygous diagnosis?** This is an important question, and one we can only partly answer with this study. The 100kGP recruited participants through NHS clinical genetics services, and clinicians may, in some cases, have had a higher index of suspicion for a recessive (homozygous) cause; for example, if they were aware of consanguinity in a family, or of other affected relatives, which could make such families more likely to be referred or recruited in the first place. If this happened more often for some groups than others, it could enrich (exaggerate) the recessive/homozygous patterns we observed, beyond what is happening in the wider population, rather than these patterns purely reflecting underlying biology. We did not have data on the reasons clinicians chose to refer specific families, so we could not directly test this. We think this is an important limitation to bear in mind, and one that future work, ideally using population-representative rather than clinically-referred cohorts, could help clarify. We discuss this further in Question 22.

**16. What did you find about genetic ancestry?**

We found that participants with South Asian genetic ancestry had a higher chance of receiving a homozygous diagnosis than participants with European ancestry, even after taking autozygosity into account. We don’t yet fully understand why. One possibility is that our measure of relatedness doesn’t fully capture everything relevant; for example, more subtle patterns of relatedness within communities that aren’t picked up by this particular measure. Another possibility relates to a known limitation of current genetic science: the reference databases used to work out whether a genetic change is harmless or disease-causing are built mostly from genetic data collected from people of European ancestry. This means there is less information available on how common a given genetic change is in South Asian populations specifically, which can make it harder to interpret such variants accurately, and could affect how often they end up being classified as diagnostic. This is a limitation of the current scientific infrastructure and data available, not a reflection of any underlying difference in the biology or genetic “quality” of different ancestry groups. We were not able to explore this further with the data available, and think it’s an important area for future research, ideally with larger and more ancestrally diverse reference datasets (see Question 22 for more on this).

**17. Was there still an unexplained gap in de novo diagnoses linked to deprivation?** Yes. Even after accounting for parental age, autozygosity, genetic ancestry, and other factors, children from more deprived areas were still somewhat less likely to receive a de novo diagnosis than we would expect. This corresponds to an estimated 12% fewer de novo diagnoses than expected, based on the rate seen in the least deprived group of participants; roughly 143 diagnoses across this cohort. We don't yet know what fully explains this residual gap. Differences in trio recruitment across deprivation levels might play a part, but even when we tried to correct for this in our analysis, the gap didn't go away, suggesting other factors are also involved; these could include things we couldn't directly measure, such as access to follow-up care or how thoroughly children were assessed clinically (we included a rough measure of how much clinical detail was recorded, but this may not fully capture these differences). We also can't identify the underlying reasons why trio recruitment itself differs by deprivation, which could include a range of factors (for example, whether both parents are available or willing to take part), so we are cautious about speculating on what might address this. It's also possible that the way families come to be referred into the study in the first place differs by deprivation in ways connected to diagnosis, and we can't rule this out either. Future work investigating experiences around recruitment could help to address these issues.

**18. Were compound heterozygous or dominant inherited diagnoses affected by deprivation?** No clear pattern was seen for these types of diagnosis in relation to deprivation.

#### Section 4: Implications and possible misinterpretations

**19. How could someone misread these results, and why would that be wrong?**

**Misreading 1: “Poorer families get worse genetic healthcare.”** The overall *chance* of getting a genetic diagnosis was the same regardless of deprivation. What differed was the *type* of diagnosis, and this is best explained by factors like trio recruitment, parental age, and family relatedness, not unequal quality of care.

**Misreading 2: “People from South Asian backgrounds have ‘worse genes’”, or “this is just explained by higher rates of consanguinity.”**

All humans carry genetic variants, and everyone’s DNA reflects some degree of relatedness-related patterns going back through their family history. What we found is that, in this dataset, South Asian ancestry was associated with a higher chance of a specific type of diagnosis (homozygous). Importantly, this was still true even when we directly compared people with the *same* measured level of relatedness (autozygosity); so the pattern is not simply explained by South Asian families in this study having, on average, higher rates of consanguinity, since that was already accounted for. Something about ancestry itself appears to matter beyond measured relatedness, and we don’t yet know what. This is a statistical pattern relevant to how diagnoses are found, not a statement about the health or genetic “quality” of any group of people. We also can’t rule out that this pattern is partly shaped by how participants were recruited into the study, rather than purely reflecting biology (see Question 15); for example, if clinical referral was more likely for families where a recessive cause was already suspected.

**Misreading 3: “Being related to your partner is bad, and this study proves it.”** Our study looked at the genetic consequence of relatedness (autozygosity) for a specific outcome; the type of genetic diagnosis found in children with developmental disorders. It does not make broader claims about relationships, families, or communities, which often carry important social and cultural value. Studies like this focus narrowly on statistical, population-level associations with genetic diagnosis, not with the acceptability of any family structure or practice.

**Misreading 4: “This means fewer children from deprived areas will be diagnosed.”** Overall diagnostic yield was equal across deprivation levels. The finding relates to a real but partial gap specifically in de novo diagnoses (about 12% fewer than expected). We don't yet know why this gap exists; for example, we don't know why trio recruitment differs by deprivation level, so we can't assume that simply asking more families to take part as a trio would close this gap.

**Misreading 5: “This proves the healthcare system is failing deprived families.”**

The 12% figure (an estimated ~143 fewer de novo diagnoses than expected across this cohort) is a real, statistically robust gap, but this study cannot say *why* it exists. We accounted for several possible explanations (parental age, autozygosity, genetic ancestry, recruiting centre, and the amount of clinical detail recorded), and a gap remained after all of these were taken into account. That tells us the explanation lies somewhere we haven’t identified or measured and does not specifically tell us that explanation is unequal care, discrimination, or a failing on the part of clinicians or services. It could equally reflect things like differences in family structure or parental availability for trio testing (see Question 20), or other factors we didn’t have data on.

**20. Could this research be used to change how genetic testing is offered?** This finding is important and worth further investigation, though the conclusions that can be drawn about solutions are limited. This study shows that trio recruitment (child plus both parents) differs by socioeconomic deprivation, and that this is linked to fewer de novo diagnoses being found. However, we don’t know *why* trio recruitment differs; the reasons could include many different things, such as whether both parents are living with the child, available, or able to take part, as well as possible differences in how testing is discussed or offered. Because these possibilities can't be distinguished with this data, it would not be right to assume that a specific change would close this gap. What this study does support is that trio recruitment patterns, and the reasons behind them, are worth understanding better; including through direct engagement with families and clinical teams, before assuming any particular intervention would help. Findings on ancestry and diagnosis type may also help clinical teams better anticipate and appropriately interpret different modes of inheritance.

**21. My child has a rare developmental disorder. What does this study mean for me and my family?** This study describes statistical patterns across thousands of participants; it cannot tell you anything about your individual child, family, or their chance of a diagnosis. Whether or not your child received a genetic diagnosis, and what type, depends on their own specific genetic and clinical circumstances, not on general patterns linked to deprivation, ancestry, or family relatedness at the population level. If you have questions about your own child’s diagnosis (or lack of one), we’d encourage you to speak with your clinical genetics team.

#### Section 5: Limitations

**22. What are the main limitations of this study?**

- IMD is a measure of the deprivation of the *area* someone lives in, not of their individual or family circumstances, so it may not fully capture a family’s actual socioeconomic situation.
- As de novo diagnoses can only be identified in trios, and trio recruitment itself differs by deprivation, we can’t fully rule out that some of what we found reflects selection into trio recruitment rather than purely biological differences.
- Relatedly, because participants were recruited through clinical genetics services rather than at random from the population, it’s possible that clinical suspicion of a recessive cause (for example, where consanguinity was already known to clinicians) made some families more likely to be referred in the first place. If so, this could enrich, or exaggerate, the homozygous/recessive diagnosis patterns we observed relative to the true underlying picture. We do not have the data to test this directly.
- This study only looked at single nucleotide variants and small insertions/deletions, not larger structural changes (CNVs), which are an important cause of some developmental disorders.
- Participants in the 100kGP are not necessarily representative of the wider population of people with developmental disorders, including in terms of ancestry; most participants have European ancestry, which limited our ability to study other ancestry groups with as much statistical confidence.
- We could not test some potentially relevant factors, such as gestational age, birth weight, or completeness of clinical information, due to data availability.
- This study was conducted in a research setting (100kGP); patterns may differ for people diagnosed through routine NHS genomic testing.

#### Section 6: Terminology

**23. Glossary of key terms**

- **De novo variant**: A genetic change present in a child but not inherited from either parent.
- **Inherited variant**: A genetic change passed down from one or both parents.

- **Homozygous diagnosis**: A diagnosis caused by the same genetic variant being inherited from both parents (two copies). Each parent typically carries only one copy and is unaffected themselves; it's only when a child inherits a copy from both parents that it causes the condition.
- **Compound heterozygous diagnosis**: A diagnosis caused by two *different* genetic variants in the same gene, one inherited from each parent.
- **Trio / non-trio**: “Trio” recruitment means the affected child and both parents were sequenced; “non-trio” means only the child, or the child and one parent.
- **Autozygosity**: The degree to which a person has inherited identical copies of DNA from both parents due to shared ancestry between the parents (relatedness).
- **Genetic ancestry**: A measure of genetic similarity to reference populations from different parts of the world, based on shared inherited DNA; distinct from race, ethnicity, or nationality.
- **Index of Multiple Deprivation (IMD)**: An official measure for England ranking small geographic areas by relative deprivation across domains including income, employment, health, and education.
- **Diagnostic yield**: The proportion of participants for whom a genetic diagnosis was identified.
